# Positive Photo Appreciation for Dementia program to improve mood and well-being in people living with early-stage Alzheimer’s disease or mild cognitive impairment and their caregivers: an exploratory randomized controlled trial

**DOI:** 10.64898/2026.12.13.26370371

**Authors:** Masumi Ishihara, Taiji Noguchi, Aiko Osawa, Takashi Sakurai, Hidenori Arai

**Author notes:** These authors equally contributed to this work (Masumi Ishihara, Taiji Noguchi). **Corresponding author:** Taiji Noguchi, PhD, Department of Community Health and Preventive Medicine, Hamamatsu University School of Medicine, 1-20-1 Handayama, Chuoku, Hamamatsu, Shizuoka 431-3192, Japan.

## Abstract

**Background:** Psychosocial interventions to improve emotional well-being in people with dementia are not well-established. This study examined the effects of the Positive Photo Appreciation for Dementia (PPA-D) program, combining photography, creative activities, and social interaction, on psychological, cognitive, and functional outcomes in people with cognitive decline and their caregivers.

**Methods:** This exploratory randomized controlled trial recruited dyads of individuals with early-stage Alzheimer’s disease or mild cognitive impairment and their caregivers from outpatients at a national geriatric hospital in Japan. Dyads were randomly assigned in a 1:1 ratio to control or intervention groups. The intervention group received a weekly 3-month PPA-D program including photography, collage-making, and group positive dialogue through appreciation. The primary outcome was participants’ depressive symptoms assessed using the Center for Epidemiologic Studies Depression Scale (CES-D), and secondary outcomes broadly included psychological, cognitive, and functional assessments.

**Results:** Recruitment was discontinued before reaching the planned sample size due to the prolonged global pandemic and the principal investigator’s move, and 17 dyads were assigned to the control (n = 9) or intervention group (n = 8). During the trial, two dropped out in the intervention group. No significant group-by-time interaction was observed for participants’ CES-D scores (coef. = 0.71; 95% confidence interval = –6.28, 7.71). Some psychological outcomes, such as positive affect and meaning in life, and global cognitive function improved, but clear between-group differences in many psychological, cognitive, and functional outcomes were not observed. No significant changes were found for caregivers’ outcomes.

**Conclusions:** This study did not demonstrate improved in depressive symptoms with the PPA-D program in participants with cognitive impairment, while exploratory findings suggest possible benefits for some psychological and cognitive outcomes. Larger trials are required to confirm the program benefits.

**Clinical trial registration:** The trial was registered with the University Hospital Medical Information Network Clinical Trials Registry (UMIN000033948).

## Introduction

Population aging has increased the importance of supporting people living with dementia or mild cognitive impairment (MCI) and the family members who care for them (World Health Organization, 2021). Alongside addressing cognitive and functional difficulties, maintaining emotional well-being is an essential goal of care (“National Institute for Health and Care Excellence: Guidelines,” 2018). Mood decline, such as depressive symptoms and emotional deterioration, is a particular concern. Previous meta-analyses have estimated their prevalence at approximately one-third among individuals living with MCI (Ismail et al., 2017) and approximately 40% among those living with early-stage dementia (Chi et al., 2015; Leung et al., 2021). Beyond their immediate emotional burden, depressive symptoms have been associated with progression from MCI to dementia and with subsequent cognitive and functional decline in people living with dementia (Ding et al., 2025; Mourao et al., 2016; Zahodne et al., 2013). These findings highlight the implications of psychosocial interventions to address depressed mood and emotions early in the course of cognitive impairment, with potential benefits for subsequent cognitive and functional health.

Arts-based activities provide opportunities for self-expression, personal choice, and social interaction as well as emotional and cognitive changes based on creativity or performance (Camic et al., 2016; Windle et al., 2018). These features align with positive psychology approaches that seek to strengthen positive emotions, immersive experiences, and meaning in life as resources for psychological well-being (Seligman et al., 2006). When people with cognitive impairment and their caregivers participate together, shared appreciation and creative activities may also provide opportunities to communicate interests and feelings beyond routine caregiving tasks, which may contribute to their mood improvement (Burnside et al., 2017; Parsa et al., 2010; Rosenberg, 2009; Schall et al., 2018).

Studies of arts-based interventions in people living with cognitive impairment have reported benefits primarily in emotional well-being and quality of life (QOL), although findings vary across outcomes and study design. For instance, the ARTEMIS trial, which combined art viewing and art-making, reported improvements in immediate emotional well-being and self-rated QOL, alongside reductions in depressed mood, anxiety, and apathy following participation (Schall et al., 2018). However, improvements by the intervention do not necessarily establish benefits over a comparison condition. A systematic review of arts and cultural-based interventions identified improvements in well-being outcomes in randomized trials, whereas cognitive benefits were largely absent (Letrondo et al., 2023). A Cochrane review specifically examining art therapy found that the available trials were too small and methodologically limited to established reliable effects on cognition, emotion, or QOL (Deshmukh et al., 2018). Although these findings are promising, the effects of arts-based interventions on depressive symptoms and emotional well-being in people living with cognitive impairment remain insufficiently established.

Drawing on positive psychology, the Positive Photo Appreciation (PPA) program was developed to combine photography, photo appreciation, collage-making, and positive group dialogue (Ishihara et al., 2018). In this program, photography allows participants to select subjects that reflect their interests and preferences, and appreciation and discussion provide opportunities to express their perspectives and receive supportive and positive responses. Collage-making offers an additional means of creative expression through selecting and arranging images. This program is theoretically grounded in the principles of positive psychology therapy that focuses on positive emotions, use of strengths, engagement, self-affirmation, and positive relations (Schotanus-Dijkstra et al., 2019; Seligman et al., 2006). The program is also based on the understanding that visual arts intervention can facilitate communication between individuals, caregivers, and others, with the evidence that nonverbal communication skills based on vision may be better preserved than verbal communication in people living with dementia (Ally et al., 2009). Previous studies among healthy community-dwelling older adults have shown that in a 12-week randomized controlled trial, the PPA program was associated with improvements in depressive symptoms and positive affect compared to the control condition (Ishihara et al., 2018), and its sustained effects were observed (Ishihara et al., 2021).

Despite these encouraging findings, the effects of the PPA program on depressive mood and emotional well-being in people with cognitive impairment, including dementia or MCI, remain insufficiently understood. More broadly, research on arts-based interventions has identified potential benefits for well-being, but differences in intervention content and outcome measures limit the generalizability and transportability of findings, and evidence for various benefits, including cognitive and functional health, remains less consistent (Letrondo et al., 2023). Because the PPA program combines creative activity with appreciation and positive dialogue, its potential effects warrant examination across several domains. Self-expression and supportive exchanges may be relevant to self-acceptance, social connections, and further QOL (Windle et al., 2018), while selecting, organizing, and discussing images engage cognitive processes (Camic et al., 2016). In addition, joint participation may offer opportunities for people living with cognitive impairment and their caregivers to interact beyond their usual caregiving roles, share enjoyable experiences, and allow caregivers to recognize the remaining abilities of the care recipient (Burnside et al., 2017; Camic et al., 2016; Okahashi et al., 2024). It may also provide positive shared experiences with possible implications for caregivers’ psychological well-being and perceived burden. Exploring these may help characterize the program’s potential effects and inform subsequent research.

In a previous study, we adapted the PPA program for people living with early-stage Alzheimer’s disease (AD) or MCI and their caregivers to develop the PPA for Dementia (PPA-D) program (Ishihara et al., 2019). In that uncontrolled feasibility study, we evaluated four weekly sessions combining photography and collage-making with positive appreciation of the participants’ work. We observed that all participants with cognitive impairment were able to operate a camera and create collages; high session attendance and positive reactions among both participants and caregivers supported the feasibility and acceptability of the program. However, the absence of a control group and the focus on immediate mood responses alone remain unclear on the effects of PPA-D on depressive symptoms and broader outcomes.

Accordingly, this study aimed to examine the effects of the PPA-D program among people with cognitive impairment, including early-stage AD and MCI, through a randomized controlled trial (RCT). We conducted the intervention in dyads of individuals living with cognitive impairment and their caregivers, and explored a broad range of their psychological, cognitive, and functional outcomes.

## Methods

### Study design and participants

This study was a single-center, two-arm, parallel-group RCT. The study was approved by the Ethics Committee of the National Center for Geriatric and Gerontology (no. 1104-3). Written informed consent was obtained from participants and their family caregivers following written and verbal explanations of the study, including the voluntary nature of participation and the right to withdraw. The protocol was in accordance with the Declaration of Helsinki. The trial was registered with the University Hospital Medical Information Network Clinical Trials Registry (UMIN000033948).

Participants were recruited from outpatient services at the National Center for Geriatrics and Gerontology in Japan, between December 2019 and August 2021. Potentially eligible patients were identified through medical record screening and referral by treating physicians. Patients interested in participating and their caregivers received individual explanations of the study before enrollment. Eligible participants were aged 65 to 84 years and had a clinical diagnosis of early-stage AD or MCI. Early-stage AD and MCI were defined based on clinical criteria (Albert et al., 2011; McKhann et al., 2011) and included those with a Mini-Mental State Examination score of at least 21 (Wyrwich et al., 2014). Exclusion criteria were use of antipsychotic medication or antidepressant; cerebrovascular disease, myocardial infarction, or an angina attack within the preceding 6 months; severe visual impairment, depression, or cancer; and any other condition judged by the principal investigator to make participation inappropriate.

The target sample size was 48 patients and their caregivers, with 24 patient-caregiver dyads per group. Based on the mean changes (standard deviation [SD]) in the Center for Epidemiologic Studies Depression Scale (CES-D) scores, the prespecified primary outcome, reported in a previous pilot trial (–7.8 [SD 7.2] in the intervention group and –0.2 [SD 4.9] in the control group) (Ishihara et al., 2018), 15 participants per group were estimated to be required to detect a between-group difference using a two-sided independent-sample t-test with a significance level of 0.05 and 90% power. The target was increased to 24 patients per group to allow for anticipated attrition.

### Randomization

Randomization was performed using block randomization methods. It was conducted after participants had agreed to participate in the study but before they were pre-assessed. Random number tables were generated using a computer by a researcher not involved in the study, using blocks of two. The randomization procedure was performed by a research assistant not involved in participant recruitment and outcome assessment. Participants were randomly assigned to either group, in a 1:1 ratio. Accordingly, participants were randomly assigned to one group receiving the PPA-D program (intervention group) or the control group. Participants and intervention providers were not blinded because of the differences between the two programs. However, the psychologists conducting participants’ outcome assessments were not informed of group allocation.

### Intervention

Drawing on the findings of our preliminary study (Ishihara et al., 2019), we delivered the PPA-D program to the intervention group. PPA-D is a group-based, multicomponent psychosocial intervention grounded in positive psychotherapy. The program combines photography and collage-making with positive group appreciation of the resulting photographs and arts-work, to foster positive emotions and self-expression.

Figure 1 provides an overview of the intervention. In the present study, the program was delivered at the research institute in 12 weekly sessions over 3 months, each lasting 90 minutes. Participants attended the sessions with their caregivers. The program consisted of four cycles of three sessions. Each of the first two sessions in a cycle included 30 minutes of photography followed by 60 minutes of group appreciation. In the first session, participants photographed subjects that reflected their interests and preferences, such as flowers, scenery, or objects. In the second session, they took self-portraits or portraits of others. The third session consisted of 60 minutes of collage-making followed by 30 minutes of group appreciation. During group appreciation, participants shared and viewed their photographs or collages and engaged in positive discussion with the group, including impressions and praise of the work. In the collage-making sessions, participants gave artworks by cutting and pasting together their portraits they had taken in the previous session, as well as photographs and drawing elements of landscapes and objects; they also gave their collages titles and shared them when presenting their work to others.

**Figure 1.**
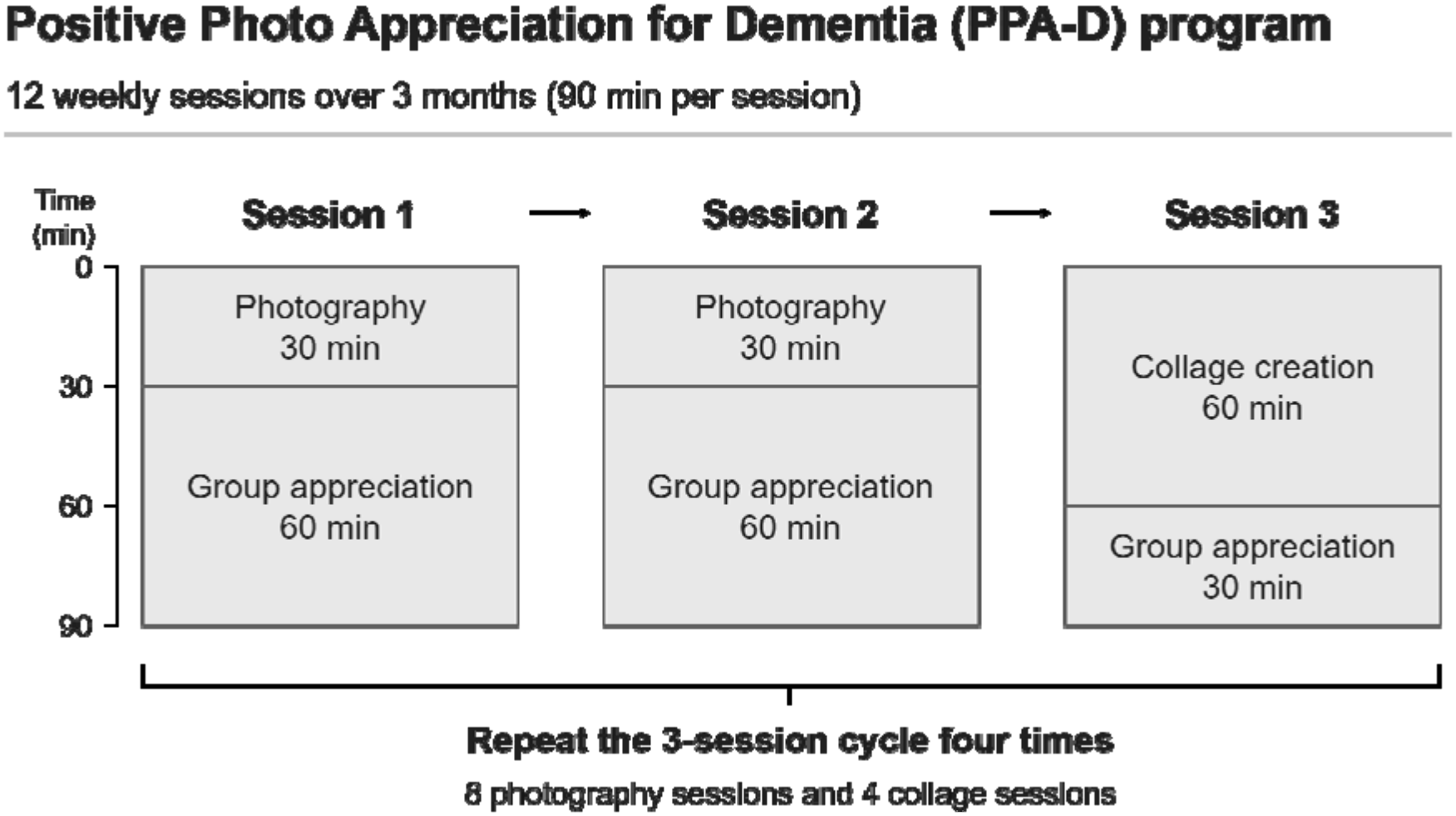
Overview of the intervention program.

Caregivers’ involvement included helping participants understand and carry out the activities, as well as taking photographs and making collages alongside them. This arrangement enabled caregivers to participate both as sources of support and as fellow participants.

Each session was led by a facilitator specializing in arts psychotherapy, with one or two trained assistants who helped participants carry out the activities. At the beginning of each session, participants received an explanation of the activities, including instructions on how to use the digital camera when applicable. The facilitator and assistants offered reassurance and clarified instructions as needed to help participants feel comfortable in the session setting. Consistent with a person-centered approach (Fazio et al., 2018), they tailored their support to each participant’s abilities and preferences, respected participants’ choices, and provided assistance with taking photographs, making collages, and expressing their ideas during group discussions.

The control group received a correspondence-based photography program (control-intervention), in which participants and caregivers took photographs in response to weekly assignments mailed by the researchers. The digital cameras used for the photography activities were the same model in the intervention and control groups and were provided.

### Outcome measures

Outcome measure assessments were conducted at baseline and 12 weeks in both groups. Detailed descriptions of the outcome measures are provided in Supplementary Table 1. Psychological and cognitive assessments of participants were administered face-to-face by psychologists, and functional assessments were rated by caregiver reports. Caregiver’s assessments were conducted using self-administered questionnaires.

The primary outcome was the change in participants’ depressive symptoms from baseline to 12 weeks, measured using the Japanese version of the CES-D (Radloff, 1977; Shima et al., 1985). The CES-D consists of 20 items assessing depressive symptoms during the preceding week, with each item scored from 0 to 3. Total scores range from 0 to 60, with higher scores indicating more severe depressive symptoms.

Secondary outcomes included psychological, cognitive, and functional indicators. Psychological outcomes included the 15-item Geriatric Depression Scale (GDS-15) (Sugishita et al., 2017), Apathy Scale (Okada, 1998), the Dementia Quality of Life instrument (D-QOL) (Suzuki et al., 2005), PERMA Profiler (Butler & Kern, 2016; Fusejima & Shiotani, 2018), the 3-item UCLA Loneliness Scale (UCLA-LS-3) (Saito et al., 2019), and self-acceptance (Nishita, 2000). D-QOL assesses subjective QOL in people living with dementia across five domains: aesthetics, belonging, negative affect, positive affect, and self-esteem. PERMA-Profiler evaluated positive psychological well-being, with the five core domains of positive emotion, engagement, relationships, meaning, and accomplishment, as well as the filler domain of overall well-being, happiness, physical health, negative emotion, and loneliness. Self-acceptance is a subscale of the Psychological Well-being Scale, based on Ryff’s framework (Ryff, 1989).

Cognitive assessment included the Japanese version of the Montreal Cognitive Assessment (MoCA-J) (Fujiwara et al., 2010), Digit Span Memory Test (DSMT) (Sugishita, 2001), Word Fluency Test (WFT) (Saito et al., 1992), Raven’s Coloured Progressive Matrices (RCPM) (Sugishita & Yamazaki, 1993), and Trail Making Test (TMT) parts A and B (Hasegawa & Hirono, 2011).

Functional assessment included basic and instrumental activities of daily living using the Barthel Index (BI) (Mahoney & Barthel, 1965) and the Lawton Instrumental Activities of Daily Living Scale (Lawton IADL Scale) (Lawton & Brody, 1969), respectively.

Caregiver’s measures included physiological and caregiving-related outcomes. Psychological assessments included the CES-D (Radloff, 1977; Shima et al., 1985), PERMA-Profiler (Butler & Kern, 2016; Fusejima & Shiotani, 2018), the UCLA-LS-3 (Saito et al., 2019), positive relationships with others (Nishita, 2000), self-acceptance (Nishita, 2000), and the Self-Compassion Scale Short Form (SCS-SF) (Arimitsu et al., 2014). Positive relationships with others are a subscale of the Psychological Well-being Scale, based on Ryff’s framework (Ryff, 1989). SCS-SF assesses overall scores and six subscales (self-kindness, self-judgment, common humanity, isolation, mindfulness, and over-identification). Caregiving-related assessments included the Japanese version of the Zarit Burden Interview (ZBI) (Arai et al., 1997) and the Neuropsychiatric Inventory Questionnaire (NPI-Q) (Kaufer et al., 2000). NPI-Q assesses domains of symptom severity and caregiver distress.

### Session attendance and immediate mood responses

Attendance rates for each program session were calculated. The current mood before and after each session was assessed using the visual analog scale (VAS), with the question “How do you feel right now?” (ranging from 0 = feeling very bad to 10 = feeling very well).

### Sociodemographic and other information

Sociodemographic characteristics included age, gender, educational attainment, and living arrangement for participants and caregivers. Caregivers’ relationship to the participant and duration of caregiving were also recorded.

### Statistical analysis

First, the descriptive statistics of the participants and their families by group were calculated. Second, session attendance rates and mood VAS scores before and after each session were summarized descriptively. Third, we conducted a linear mixed-effects model to examine the effect of the program on the outcomes, applying the intention-to-treat principle. Each model included group, time, and their interaction as fixed effects and an individual-level random intercept. We obtained unstandardized regression coefficients (coef.) and 95% confidence intervals (CIs) for the group-by-time interaction on outcomes. All available data were analyzed according to group allocation under a missing-at-random assumption. Additionally, the Hedges’ *g* for the adjusted mean differences between the groups was calculated.

As a post hoc sensitivity analysis, analysis of covariance (ANCOVA) was performed for each outcome, with the 12-week score as the dependent variable, treatment group as the independent variable, and the corresponding baseline score as a covariate. These analyses included participants with available scores at both assessment points.

Secondary outcomes were analyzed without adjustment for multiple comparisons, and the findings were interpreted exploratorily.

The significance level was set at < 0.05. All statistical analyses were conducted using R software (Version 4.5.2 for Windows; R Foundation for Statistical Computing, Austria).

## Results

Figure 2 shows the flow of participants through the trial. Recruitment was discontinued in August 2021 before the planned sample size was reached because of the continuing effects of the Coronavirus disease 2019 pandemic and the principal researcher’s move to another institution; therefore, the findings were interpreted as exploratory. Ultimately, a total of 17 dyads were included in the trial and randomly assigned to the intervention (n = 8) or control group (n = 9), with the trial conducted over three separate 12-week periods. In the intervention group, two participants dropped out before completing the program and did not undergo the post-assessment (one because of a hospitalization unrelated to the intervention, and the other because the caregiver changed jobs and could no longer accompany them to the weekly sessions). In the control group, all participants completed the trial period and post-assessment. Consequently, all 17 participants were included in the primary analysis with available outcome data, and 15 participants after excluding those missing the post-assessment were included in the sensitivity analysis. No intervention-related adverse events were reported during the trial periods.

**Figure 2.**
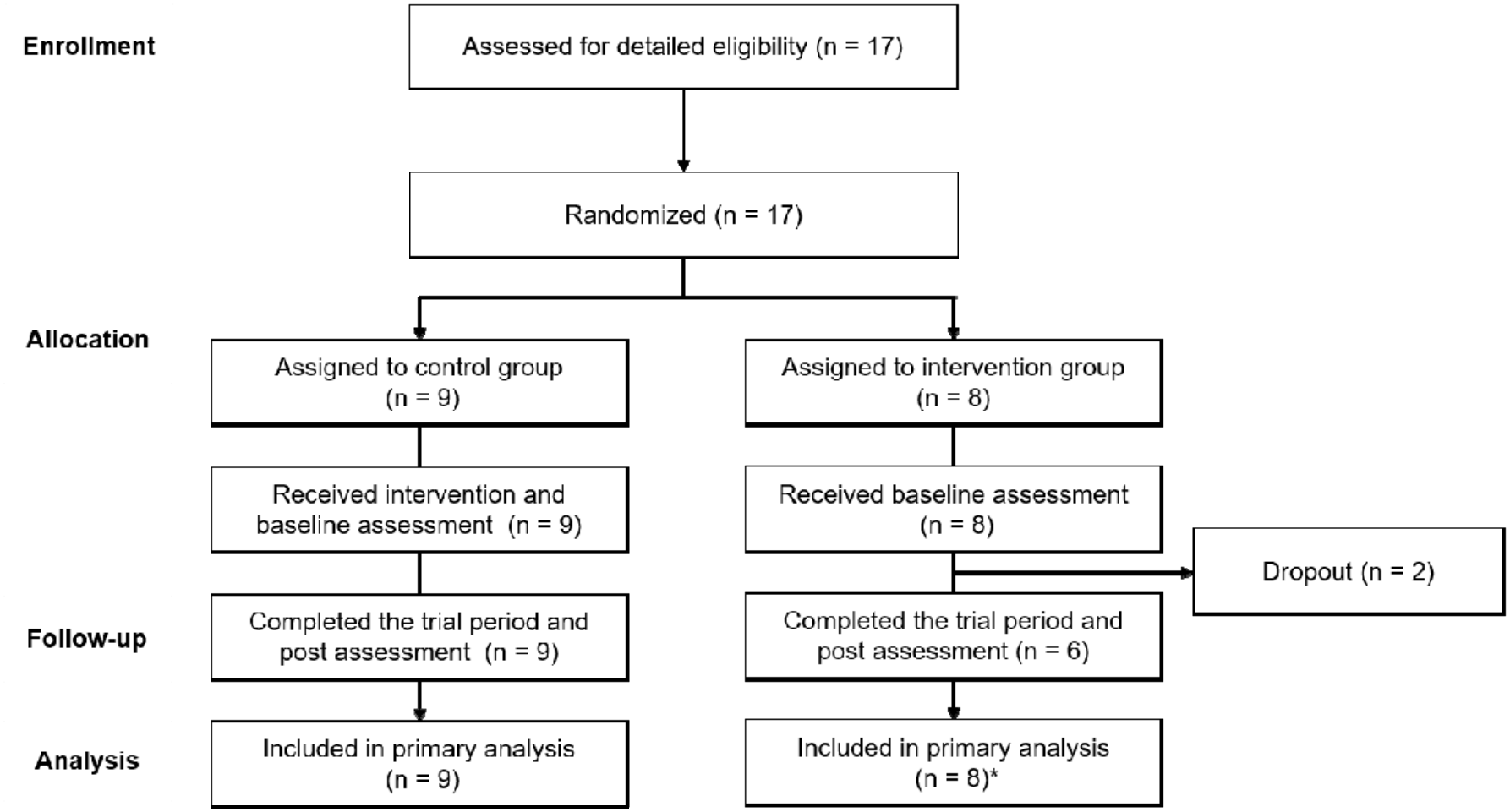
Sample flow. The number indicates the dyad. *Post-assessment data available: n = 6; pre assessment data only: n = 2.

Supplementary Table 2 presents the baseline characteristics and outcome scores of the participants living with cognitive impairment and their caregivers. The mean age (SD) of the participants was 77.1 (3.8) years in the control group and 78.4 (4.3) years in the intervention group. Women accounted for 44% and 63%, respectively. All the participants in the control group and seven of eight in the intervention group lived with others. The mean (SD) age of caregivers was 67.9 years (12.3) in the control group and 67.0 (13.0) years in the intervention group. Most caregivers were women (78% and 88%, respectively). Spouses accounted for 78% of caregivers in the control group and 50% in the intervention group. The mean caregiving duration was 0.9 and 1.3 years, respectively.

Among participants who completed the program, attendance ranged from 75 to 100%, and attendance among caregivers who completed pre– and post-assessments ranged from 17 to 100% (Supplementary Table 3). The mean mood VAS scores were higher after each session than before for both participants and caregivers (Supplementary Table 4; participants, 4.1 to 7.1 for before and 8.1 to 9.4 for after; caregivers, 4.3 to 6.2 for before and 6.9 to 8.8 for after).

Table 1 shows the CES-D scores between pre– and post-intervention periods. Mean (SD) scores at baseline and 12 weeks were 8.9 (7.4) and 5.1 (5.4), respectively, in the control group, and 12.9 (14.9) and 13.3 (11.0), respectively, in the intervention group. The group-by-time interaction was not statistically significant (coef. = 0.71, 95% CI = –6.28 to 7.71; *P* = 0.829; Hedges’ *g* = 0.059). Figure 3 plots individual scores for both groups. Scores in the control group decreased or remained unchanged, while those in the intervention group included decreases, increases, and no change.

**Figure 3.**
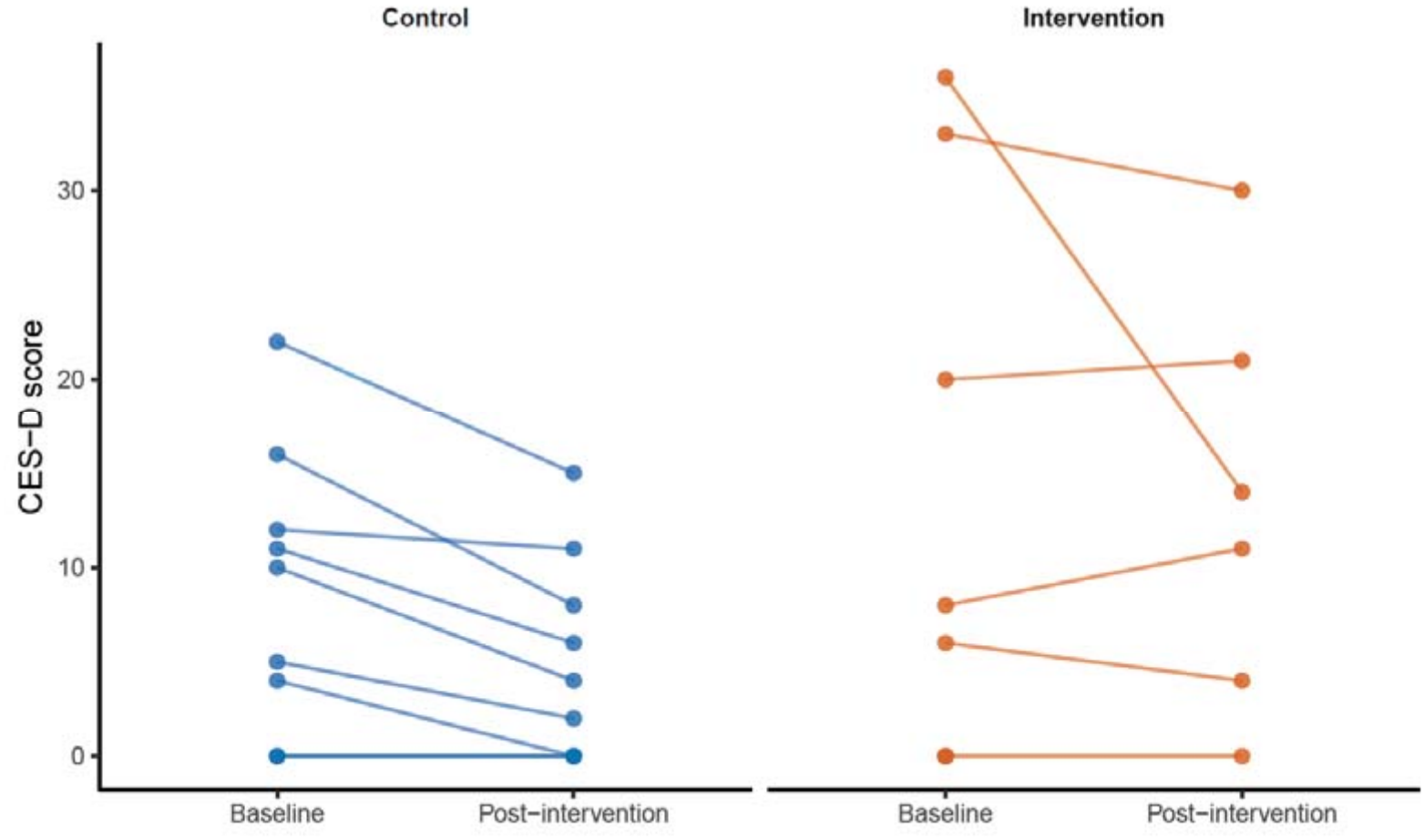
CES-D scores for individuals between pre– and post-intervention periods. Lines connect each participant’s baseline and post-intervention scores. Two-intervention-group participants with no post-intervention data are not shown (their baseline score was 0). CES-D, Center for Epidemiologic Studies Depression Scale.

**Table 1.** CES-D scores between pre– and post-intervention periods.

|  | Control group |  | Intervention group |  | Group x Time | *P*-value | Hedges’ *g* |
|  | Pre | Post | Pre | Post |  |  |  |
|  | Mean (SD) | Mean (SD) | Mean (SD) | Mean (SD) | Coef. (95% CI) |  |  |
|---|---|---|---|---|---|---|---|
| CES-D | 8.9 (7.4) | 5.1 (5.4) | 12.9 (14.9) | 13.3 (11.0) | 0.71 (-6.28, 7.71) | 0.829 | 0.059 |

CES-D, Center for Epidemiologic Studies Depression Scale; CI, confidence interval; coef., unstandardized regression coefficient; SD, standard deviation.
Pre/post n: control = 9/9; intervention = 8/6; mixed-effects models included all 17 participants.
Values are mean scores on available observations at each assessment point. The group-by-time interaction was estimated using a linear mixed-effects model that included participants with baseline data only.

Table 2 presents the exploratory analyses of secondary outcomes among participants living with cognitive impairment. For psychological outcomes, mean scores of the D-QOL positive affect increased in the intervention group (from 2.9 to 3.3), whereas they decreased in the control group (from 3.4 to 3.0); a significant group-by-time interaction favored the intervention (coef. = 1.05, 95% CI = 0.40 to 1.71; *P* = 0.004; Hedges’ *g* = 0.980). Meanwhile, mean scores for the PERMA engagement increased in the intervention group (from 5.0 to 5.9) and decreased in the control group (from 6.5 to 5.3); the group-by-time interaction showed significant (coef. = 2.05, 95% CI = 0.15 to 3.96; *P* = 0.036; Hedges’ *g* = 1.055). Mean scores for PERMA meaning slightly increased in the intervention group (from 5.6 to 5.7) while they decreased in the control group (from 5.8 to 4.9); the group-by-time interaction was significant (coef. = 1.22, 95% CI = 0.21 to 2.23; *P* = 0.022; Hedges’ *g* = 0.535). No significant interactions were observed for the remaining psychological outcomes.

**Table 2.**
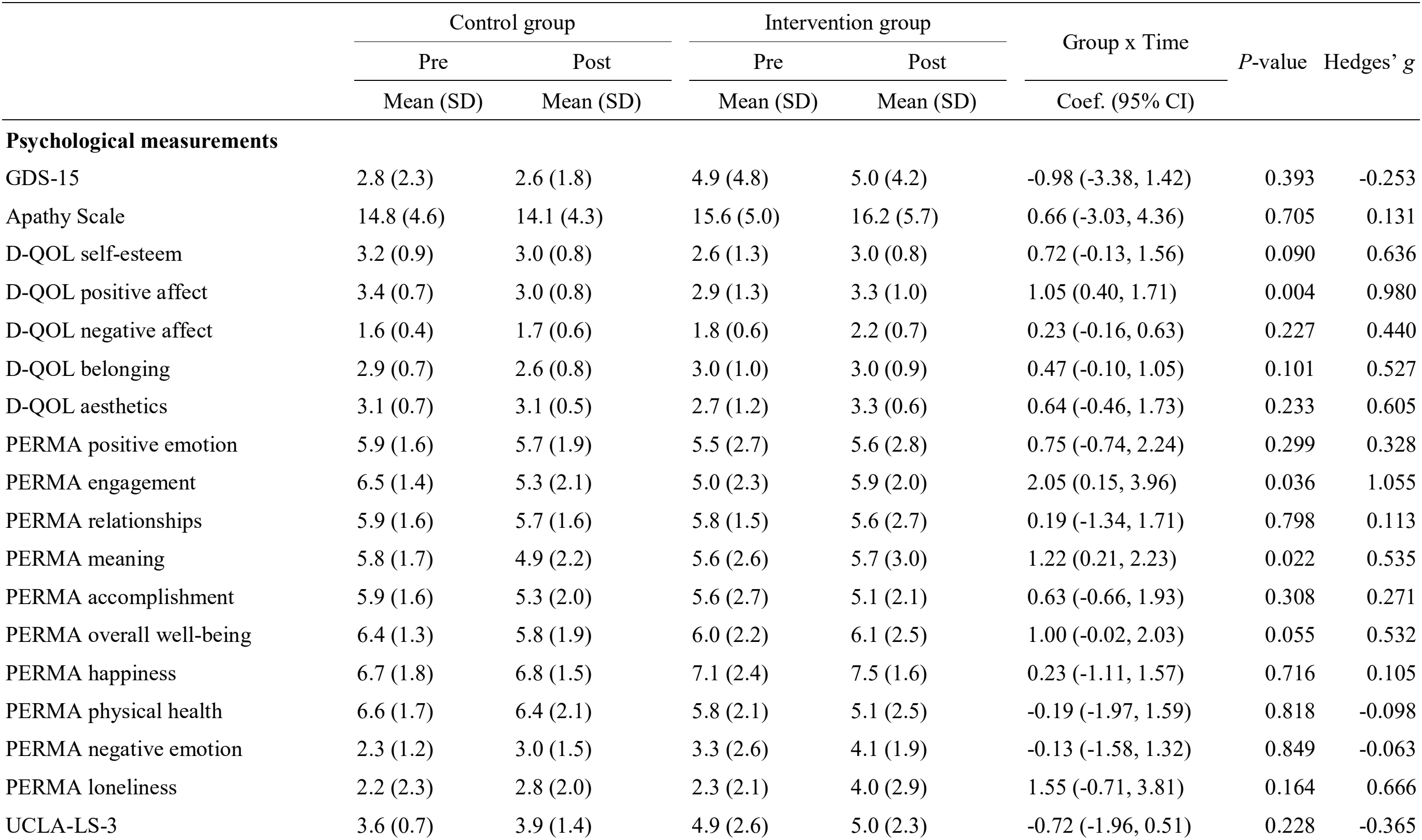
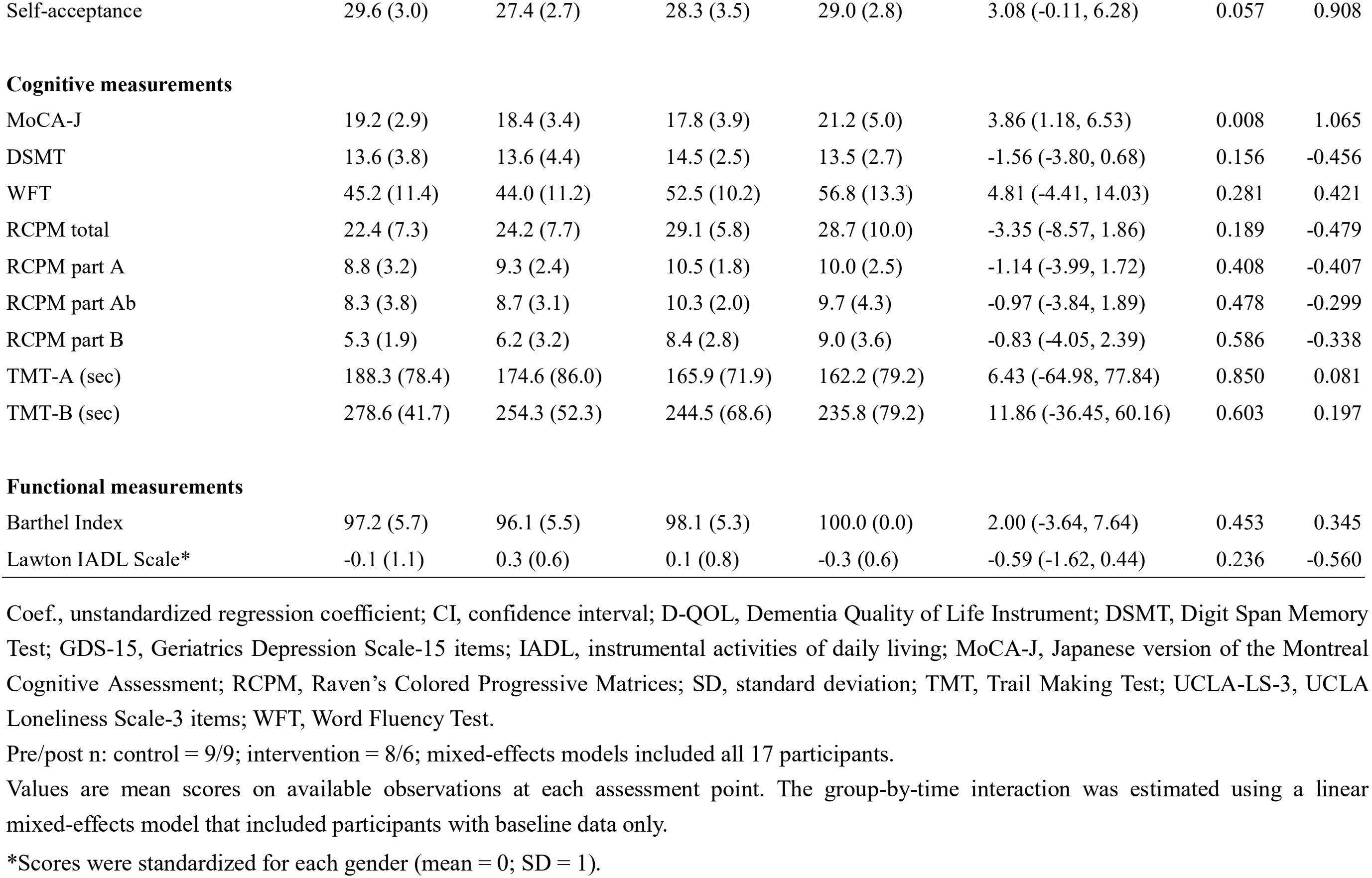
Additional outcomes between pre– and post-intervention periods among the participants living with cognitive impairment.

|  | Control group |  | Intervention group |  | Group x Time | *P*-value | Hedges’ *g* |
|  | Pre | Post | Pre | Post |  |  |  |
|  | Mean (SD) | Mean (SD) | Mean (SD) | Mean (SD) | Coef. (95% CI) |  |  |
|---|---|---|---|---|---|---|---|
| **Psychological measurements** |  |  |  |  |  |  |  |
| GDS-15 | 2.8 (2.3) | 2.6 (1.8) | 4.9 (4.8) | 5.0 (4.2) | -0.98 (-3.38, 1.42) | 0.393 | -0.253 |
| Apathy Scale | 14.8 (4.6) | 14.1 (4.3) | 15.6 (5.0) | 16.2 (5.7) | 0.66 (-3.03, 4.36) | 0.705 | 0.131 |
| D-QOL self-esteem | 3.2 (0.9) | 3.0 (0.8) | 2.6 (1.3) | 3.0 (0.8) | 0.72 (-0.13, 1.56) | 0.090 | 0.636 |
| D-QOL positive affect | 3.4 (0.7) | 3.0 (0.8) | 2.9 (1.3) | 3.3 (1.0) | 1.05 (0.40, 1.71) | 0.004 | 0.980 |
| D-QOL negative affect | 1.6 (0.4) | 1.7 (0.6) | 1.8 (0.6) | 2.2 (0.7) | 0.23 (-0.16, 0.63) | 0.227 | 0.440 |
| D-QOL belonging | 2.9 (0.7) | 2.6 (0.8) | 3.0 (1.0) | 3.0 (0.9) | 0.47 (-0.10, 1.05) | 0.101 | 0.527 |
| D-QOL aesthetics | 3.1 (0.7) | 3.1 (0.5) | 2.7 (1.2) | 3.3 (0.6) | 0.64 (-0.46, 1.73) | 0.233 | 0.605 |
| PERMA positive emotion | 5.9 (1.6) | 5.7 (1.9) | 5.5 (2.7) | 5.6 (2.8) | 0.75 (-0.74, 2.24) | 0.299 | 0.328 |
| PERMA engagement | 6.5 (1.4) | 5.3 (2.1) | 5.0 (2.3) | 5.9 (2.0) | 2.05 (0.15, 3.96) | 0.036 | 1.055 |
| PERMA relationships | 5.9 (1.6) | 5.7 (1.6) | 5.8 (1.5) | 5.6 (2.7) | 0.19 (-1.34, 1.71) | 0.798 | 0.113 |
| PERMA meaning | 5.8 (1.7) | 4.9 (2.2) | 5.6 (2.6) | 5.7 (3.0) | 1.22 (0.21, 2.23) | 0.022 | 0.535 |
| PERMA accomplishment | 5.9 (1.6) | 5.3 (2.0) | 5.6 (2.7) | 5.1 (2.1) | 0.63 (-0.66, 1.93) | 0.308 | 0.271 |
| PERMA overall well-being | 6.4 (1.3) | 5.8 (1.9) | 6.0 (2.2) | 6.1 (2.5) | 1.00 (-0.02, 2.03) | 0.055 | 0.532 |
| PERMA happiness | 6.7 (1.8) | 6.8 (1.5) | 7.1 (2.4) | 7.5 (1.6) | 0.23 (-1.11, 1.57) | 0.716 | 0.105 |
| PERMA physical health | 6.6 (1.7) | 6.4 (2.1) | 5.8 (2.1) | 5.1 (2.5) | -0.19 (-1.97, 1.59) | 0.818 | -0.098 |
| PERMA negative emotion | 2.3 (1.2) | 3.0 (1.5) | 3.3 (2.6) | 4.1 (1.9) | -0.13 (-1.58, 1.32) | 0.849 | -0.063 |
| PERMA loneliness | 2.2 (2.3) | 2.8 (2.0) | 2.3 (2.1) | 4.0 (2.9) | 1.55 (-0.71, 3.81) | 0.164 | 0.666 |
| UCLA-LS-3 | 3.6 (0.7) | 3.9 (1.4) | 4.9 (2.6) | 5.0 (2.3) | -0.72 (-1.96, 0.51) | 0.228 | -0.365 |
| Self-acceptance | 29.6 (3.0) | 27.4 (2.7) | 28.3 (3.5) | 29.0 (2.8) | 3.08 (-0.11, 6.28) | 0.057 | 0.908 |
| **Cognitive measurements** |  |  |  |  |  |  |  |
| MoCA-J | 19.2 (2.9) | 18.4 (3.4) | 17.8 (3.9) | 21.2 (5.0) | 3.86 (1.18, 6.53) | 0.008 | 1.065 |
| DSMT | 13.6 (3.8) | 13.6 (4.4) | 14.5 (2.5) | 13.5 (2.7) | -1.56 (-3.80, 0.68) | 0.156 | -0.456 |
| WFT | 45.2 (11.4) | 44.0 (11.2) | 52.5 (10.2) | 56.8 (13.3) | 4.81 (-4.41, 14.03) | 0.281 | 0.421 |
| RCPM total | 22.4 (7.3) | 24.2 (7.7) | 29.1 (5.8) | 28.7 (10.0) | -3.35 (-8.57, 1.86) | 0.189 | -0.479 |
| RCPM part A | 8.8 (3.2) | 9.3 (2.4) | 10.5 (1.8) | 10.0 (2.5) | -1.14 (-3.99, 1.72) | 0.408 | -0.407 |
| RCPM part Ab | 8.3 (3.8) | 8.7 (3.1) | 10.3 (2.0) | 9.7 (4.3) | -0.97 (-3.84, 1.89) | 0.478 | -0.299 |
| RCPM part B | 5.3 (1.9) | 6.2 (3.2) | 8.4 (2.8) | 9.0 (3.6) | -0.83 (-4.05, 2.39) | 0.586 | -0.338 |
| TMT-A (sec) | 188.3 (78.4) | 174.6 (86.0) | 165.9 (71.9) | 162.2 (79.2) | 6.43 (-64.98, 77.84) | 0.850 | 0.081 |
| TMT-B (sec) | 278.6 (41.7) | 254.3 (52.3) | 244.5 (68.6) | 235.8 (79.2) | 11.86 (-36.45, 60.16) | 0.603 | 0.197 |
| **Functional measurements** |  |  |  |  |  |  |  |
| Barthel Index | 97.2 (5.7) | 96.1 (5.5) | 98.1 (5.3) | 100.0 (0.0) | 2.00 (-3.64, 7.64) | 0.453 | 0.345 |
| Lawton IADL Scale* | -0.1 (1.1) | 0.3 (0.6) | 0.1 (0.8) | -0.3 (0.6) | -0.59 (-1.62, 0.44) | 0.236 | -0.560 |

Coef., unstandardized regression coefficient; CI, confidence interval; D-QOL, Dementia Quality of Life Instrument; DSMT, Digit Span Memory Test; GDS-15, Geriatrics Depression Scale-15 items; IADL, instrumental activities of daily living; MoCA-J, Japanese version of the Montreal Cognitive Assessment; RCPM, Raven’s Colored Progressive Matrices; SD, standard deviation; TMT, Trail Making Test; UCLA-LS-3, UCLA Loneliness Scale-3 items; WFT, Word Fluency Test.
Pre/post n: control = 9/9; intervention = 8/6; mixed-effects models included all 17 participants.
Values are mean scores on available observations at each assessment point. The group-by-time interaction was estimated using a linear mixed-effects model that included participants with baseline data only.
\*Scores were standardized for each gender (mean = 0; SD = 1).

Among cognitive outcomes, mean MoCA-J scores increased from 17.8 to 21.2 in the intervention group and decreased from 19.2 to 18.4 in the control group, and the group-by-time interaction was significant, favoring the intervention group (Table 3: coef. = 3.86, 95% CI 1.18 to 6.53; *P* = 0.008; Hedges’ *g* = 1.065). However, no significant interactions were observed for the other cognitive measures.

**Table 3.** Caregivers’ outcomes between pre– and post-intervention periods.

|  | Control group |  | Intervention group |  | Group x Time | *P*-value | Hedges’ *g* |
|  | Pre | Post | Pre | Post |  |  |  |
|  | Mean (SD) | Mean (SD) | Mean (SD) | Mean (SD) | Coef. (95% CI) |  |  |
|---|---|---|---|---|---|---|---|
| **Psychological measurements** |  |  |  |  |  |  |  |
| CES-D | 9.2 (7.4) | 11.4 (5.3) | 11.1 (6.3) | 10.8 (7.1) | -2.33 (-8.55, 3.89) | 0.435 | -0.320 |
| PERMA positive emotion | 7.3 (1.4) | 7.1 (1.9) | 6.8 (1.7) | 5.8 (1.1) | -0.05 (-0.97, 0.86) | 0.901 | -0.032 |
| PERMA engagement | 7.9 (1.3) | 7.6 (1.4) | 8.3 (1.1) | 7.1 (1.0) | -0.64 (-1.92, 0.63) | 0.295 | -0.502 |
| PERMA relationships | 6.9 (1.9) | 6.7 (2.2) | 7.1 (1.8) | 5.9 (0.8) | -0.21 (-1.52, 1.10) | 0.732 | -0.108 |
| PERMA meaning | 6.7 (1.4) | 6.7 (1.7) | 6.1 (2.1) | 5.6 (1.1) | 0.04 (-1.67, 1.75) | 0.958 | 0.023 |
| PERMA accomplishment | 6.6 (1.3) | 6.5 (1.6) | 6.5 (1.7) | 5.9 (0.5) | -0.03 (-1.38, 1.32) | 0.964 | -0.019 |
| PERMA overall well-being | 7.6 (1.2) | 7.4 (1.5) | 7.5 (1.6) | 6.6 (0.7) | -0.06 (-0.92, 0.81) | 0.892 | -0.037 |
| PERMA happiness | 8.1 (1.7) | 7.9 (1.5) | 8.1 (1.7) | 7.7 (1.8) | 0.03 (-1.65, 1.71) | 0.970 | 0.017 |
| PERMA physical health | 6.2 (2.7) | 6.6 (2.7) | 5.9 (2.0) | 5.5 (1.8) | -0.71 (-2.59, 1.17) | 0.432 | -0.277 |
| PERMA negative emotion | 4.6 (2.5) | 3.9 (1.9) | 4.8 (2.2) | 5.3 (2.1) | 0.78 (-0.95, 2.51) | 0.349 | 0.311 |
| PERMA loneliness | 2.8 (2.2) | 2.9 (2.4) | 4.0 (2.8) | 3.5 (1.4) | -0.61 (-3.34, 2.11) | 0.634 | -0.232 |
| UCLA-LS-3 | 4.4 (1.3) | 4.7 (1.4) | 4.0 (1.2) | 4.8 (1.2) | 0.35 (-0.59, 1.29) | 0.439 | 0.259 |
| Positive relationships with others | 25.8 (4.9) | 26.4 (5.9) | 27.5 (5.8) | 24.5 (3.4) | -1.93 (-7.28, 3.42) | 0.447 | -0.345 |
| Self-acceptance | 31.0 (2.5) | 29.2 (4.1) | 30.5 (3.8) | 28.7 (1.9) | 1.42 (-1.47, 4.30) | 0.305 | 0.422 |
| SCS-SF overall | 37.8 (4.7) | 39.0 (4.2) | 39.9 (4.6) | 39.0 (6.2) | -1.85 (-6.41, 2.71) | 0.397 | -0.374 |
| SCS-SF self-kindness | 5.9 (0.9) | 6.7 (1.0) | 7.1 (2.2) | 5.8 (1.2) | -1.56 (-3.21, 0.10) | 0.062 | -0.887 |
| SCS-SF self-judgment | 6.6 (1.7) | 6.3 (1.9) | 5.6 (2.4) | 7.2 (1.2) | 1.42 (-1.04, 3.89) | 0.230 | 0.664 |
| SCS-SF common humanity | 6.9 (0.9) | 7.2 (1.6) | 7.4 (2.1) | 6.3 (1.2) | -1.07 (-3.07, 0.93) | 0.265 | -0.647 |
| SCS-SF isolation | 5.8 (1.5) | 5.1 (1.5) | 5.3 (2.1) | 5.3 (2.0) | 0.32 (-1.15, 1.78) | 0.646 | 0.167 |
| SCS-SF mindfulness | 6.8 (1.2) | 7.4 (1.2) | 8.0 (1.3) | 7.5 (1.2) | -0.89 (-2.24, 0.45) | 0.174 | -0.677 |
| SCS-SF over-identification | 5.9 (2.2) | 6.2 (2.1) | 6.5 (2.6) | 6.8 (2.4) | -0.28 (-1.77, 1.20) | 0.687 | -0.113 |
| **Caregiving-related measurements** |  |  |  |  |  |  |  |
| ZBI | 17.7 (10.1) | 14.9 (8.0) | 17.5 (11.3) | 20.8 (14.0) | 4.39 (-3.25, 12.03) | 0.238 | 0.389 |
| NPI-Q severity domain | 6.9 (9.8) | 4.0 (5.2) | 5.9 (6.3) | 9.5 (8.6) | 6.00 (-2.74, 14.73) | 0.163 | 0.680 |
| NPI-Q distress domain | 3.4 (4.3) | 3.0 (2.7) | 4.5 (3.5) | 7.8 (5.6) | 3.47 (-0.35, 7.28) | 0.072 | 0.836 |

CES-D, Center for Epidemiologic Studies Depression Scale; coef., unstandardized regression coefficient; CI, confidence interval; NPI-Q, Neuropsychiatric Inventory-Questionnaire; SD, standard deviation; SCS-SF, Self-Compassion Scale-Short Form; UCLA-LS-3, UCLA Loneliness Scale-3 items; ZBI, Zarit Burden Interview.
Pre/post n: control = 9/9; intervention = 8/6; mixed-effects models included all 17 participants.
Values are mean scores on available observations at each assessment point. The group-by-time interaction was estimated using a linear mixed-effects model that included participants with baseline data only.

For functional outcomes, BI and Lawton IADL Scale scores tended to increase and decrease in the intervention group, respectively, with neither significant group-by-time interaction observed (Table 3).

Table 3 summarizes the exploratory analyses of caregivers’ outcomes. No significant group-by-time interactions were observed for any psychological or caregiving-related outcomes. Among psychological outcomes, mean scores of the SCS-SF self-kindness domain decreased from 7.1 to 5.8 in the intervention group and increased from 5.9 to 6.7 in the control group, and the estimated interaction indicated a less favorable change in the intervention group, although the 95% CI included zero (mean scores: from 5.9 to 6.7 in the control group; from 7.1 to 5.8 in the intervention group; coef. = –1.56, 95% CI = –3.21 to 0.10; *P* = 0.062; Hedges’ *g* = –0.887). For caregiving-related outcomes, NPI-Q distress scores increased from 4.5 to 7.8 in the intervention group and decreased from 3.4 to 3.0 in the control group, and the estimated interaction likewise indicated a less favorable change in the intervention group, although the 95% CI included zero (coef. = 3.47, 95% CI = –0.35 to 7.28; *P* = 0.072; Hedges’ *g* = 0.836).

In the sensitivity analyses using ANCOVA (Supplementary Tables 5 and 6), the between-group difference in participants’ CES-D scores remained not significant (coef. = 3.16, 95% CI = –2.56 to 8.88; *P* = 0.253). Differences favoring the intervention group remained significant for D-QOL positive affect, PERMA meaning, and MoCA-J. The difference in PERMA engagement was in the same direction as the primary analysis but was not significant. Among caregivers, the difference in SCS-SF self-kindness also indicated a less favorable outcome in the intervention group but was not significant. Caregivers’ NPI-Q distress scores were significantly higher in the intervention group than in the control group.

## Discussion

This study examined the effects of the PPA-D program on participants living with early-stage AD or MCI through an RCT design. The PPD-D program showed no clear difference in changes in depressive symptoms, the primary outcome. Exploratory analyses suggested differences favoring the intervention in some indicators of subjective and psychological well-being, including positive affect, engagement, and meaning in life, and global cognitive function, whereas no clear benefits were observed for caregivers. These findings suggest possible benefits in selective outcomes in people living with cognitive impairment, but their exploratory nature and the small sample warrant cautious interpretation.

The present study did not demonstrate a beneficial effect on depressive symptoms, unlike the earlier PPA trial in healthy older adults (Ishihara et al., 2018). Previous findings from visual art interventions among people living with MCI have also varied. Masika et al. (Masika et al., 2022) reported reduced depressive symptoms immediately after treatment, whereas Mahendran et al. (Mahendran et al., 2018) found cognitive improvements without significant reductions in depressive symptoms following an intervention combining art viewing, creation, and discussion. These findings suggest that benefits from creative activities may differ across outcome domains, and may be modest for improvement of depressive symptoms. However, in the present study, some participants had low baseline CES-D scores, which may have limited their scope for improvement. Additionally, the small sample limited the precision with which we could confirmatively estimate program effects on depressive symptoms.

Before and after the session, immediate favorable changes in mood were consistently observed. A similar pattern was found in an earlier feasibility study (Ishihara et al., 2019). This suggests a positive emotional response to the program’s activities, but it should be distinguished from depressive symptom improvement. Mood changes in each session were uncontrolled observations, and further, it is unclear whether they lead to lasting effects. Still, exploratory findings on positive emotions and sense of meaning in life suggest potential benefits in these domains. Although these results should be interpreted cautiously, future research needs to test whether positive experiences during sessions extend to daily life and contribute to continued well-being.

The program in this study aimed to support positive psychological experiences through opportunities for self-expression, recognition, and shared participation. Choosing what to photograph and creating collages allowed participants to express their preferences and perspectives, while group appreciation and dialogue provided opportunities for others to acknowledge their work. Although individual preference for art activities may vary, the use of photography as a familiar everyday activity may make the program appealing even to people with little prior interest in the arts. In a previous qualitative study of gallery-based arts activities, participants living with dementia described enjoying a break from everyday routines, feeling mentally stimulated, and valuing conversations with others (Camic et al., 2016). These suggest shared arts activities can provide opportunities for positive experiences, including enjoyment, engagement, and social interaction. In this program, participating alongside their caregivers may have offered reassurance and practical support, enabling participants to engage more confidently in unfamiliar activities. Additionally, shared creative activities and discussion may have provided participants with opportunities to demonstrate their interests and abilities, share pleasant experiences with their caregivers, receive praise from others, and appreciate their own work. These processes could help explain the exploratory findings for positive affect and sense of meaning in life. However, as these participants’ experiences and recognition changes were not directly assessed and are only speculative, these interpretations remain hypotheses for future research.

The difference in MoCA-J scores favoring the intervention was consistent across the primary and sensitivity analyses. Photography, collage-making, and group discussion may have provided cognitive stimulation through attention, planning, and verbal expression (Lin et al., 2022; Mahendran et al., 2018), potentially contributing to improved global cognitive performance. However, findings across cognitive measures were mixed: estimates for DSMT, RCPM, and TMT showed unfavorable directions for the intervention group, although confidence intervals including zero. These contrasting patterns limit interpretation of the MoCA-J finding as evidence of a generalized cognitive benefit. Given the small sample and exploratory nature of the analyses, larger trials are required to confirm this finding and clarify the extent of any cognitive benefits.

Caregivers’ outcomes showed no clear improvement. Estimates for the self-kindness domain in self-compassion and distress related to participants’ neuropsychiatric symptoms indicated less favorable patterns in the intervention group, although both confidence intervals included zero. These exploratory findings do not establish adverse effects but suggest that caregivers’ experiences of joint participation warrant further examination. Previous research suggests that shared arts activities can provide enjoyment and opportunities for caregivers to recognize the remaining abilities of people living with cognitive impairment (Camic et al., 2016). However, shared experiences may not translate into improved psychological outcomes, as shown in a previous study where caregivers reported positive interactions without improvement in depressive symptoms (Okahashi et al., 2024). In the present study, caregivers had dual roles as supporters and fellow participants, which may have limited their opportunities to focus on their own enjoyment while accompanying participants to weekly session may also have placed additional demands on caregivers. Furthermore, this study included participants with early-stage dementia or MCI, and the caregivers had also been engaged in caregiving for a relatively short duration, approximately one year on average. Previous research suggested that family caregivers of people living with MCI experienced uncertainty and anxiety as they adapted to changes in their relatives’ functioning (Kuo et al., 2025). Caregivers in our study may likewise have been concerned about further cognitive decline and its implications for their family member’s daily lives. Such concerns may have made caregivers more attentive to how their family members were managing the activities, leaving less able to engage in the activities themselves. Future investigations should examine both the benefits and demands of dyadic participation and consider additional facilitation to support caregivers’ own engagement.

There are several limitations in this study. First, recruitment ended before the planned sample size was reached. The small sample limited statistical power and the precision of effect estimates. It also precluded reliable subgroup analyses to examine whether intervention effects differed according to participant or caregiver characteristics. Therefore, we could not identify subgroups that might benefit more or less from the program. Second, a broad range of secondary outcomes was assessed on an exploratory basis. Without adjustment for multiple comparisons, findings for these outcomes should be interpreted as hypothesis-generating. Accordingly, identifying their effects requires further studies designed to confirm specific hypotheses. Third, the 12-week outcome assessments took place immediately after the intervention, with no subsequent follow-up. Therefore, the long-term effects after the program ended remain unclear. Finally, this single-center study included people living with early-stage AD or MCI who could participate with their family caregivers. The findings may not generalize to people with more advanced dementia, those without available family support, or populations in other settings.

Despite the above limitations, this study’s exploratory findings highlight the implications of further investigating psychosocial interventions that support emotional well-being in people living with early-stage dementia or MCI. Depressive symptoms are common at these stages and have been associated with subsequent cognitive and functional decline (Ding et al., 2025; Mourao et al., 2016; Zahodne et al., 2013). Promoting positive emotions and engagement in meaningful activities, including arts, creativity, and positive interactions, may help support everyday life and well-being among people living with cognitive impairment. Future trials should assess sustained benefits and participation demands for people with cognitive impairment and their caregivers to inform dementia care policy and service provision.

## Conclusion

This study found no clear between-group difference in changes in depressive symptoms among people living with early-stage AD or MCI. Exploratory findings suggest a favorable pattern for the program for positive affect, meaning in life, and global cognition, while caregivers showed no clear improvement. These findings warrant confirmation in larger trials that assess both the potential benefits for participants with cognitive impairment and the benefits and demands of joint participation for caregivers.

## Acknowledgements

We wish to express our sincere gratitude to the late Dr. Tami Saito, National Center for Geriatrics and Gerontology, for the valuable contributions to the study. We also appreciate Dr. Izumi Kuratsubo, National Center for Geriatrics and Gerontology, Prof. Kenta Murotani, Kurume University, and Prof. Toru Shiotani, Kanazawa Institute of Technology, for their contributions to the study. We also thank Yuko Morinaka, Tomoko Nakajima, and Ai Emoto, research assistants at the National Center for Geriatrics and Gerontology, for their supports in the study.

## Author contributions

MI conceptualized and designed the study, participated in data collection, conducted the intervention, and reviewed and critically revised the manuscript. TN supported the conceptualization of the study, analyzed the data, interpreted the results, and drafted the manuscript. AO, TS, and HA supported the conceptualization and design of the study and reviewed and critically revised the manuscript. All authors approved the final version of the manuscript.

## Funding

This work was supported by the Japan Society for the Promotion of Science (JSPS) KAKENHI (grant number 19K11408, 24K20158, 26H00568). The funding sources had no role in the study design, data collection, analysis, or decision to publish or prepare the manuscript.

## Ethical considerations

The study was approved by the Ethics Committee of the National Center for Geriatric and Gerontology (no. 1104-3). The protocol was in accordance with the Declaration of Helsinki.

## Consent to participate

Written informed consent was obtained from participants and their family caregivers following written and verbal explanations of the study, including the voluntary nature of participation and the right to withdraw.

## Consent for publication

Not applicable.

## Conflict of interest statement

The authors declare no conflicts of interest.

## Data availability statement

The data that support the findings of this study and the study protocol are available on request from the corresponding author. The data are not publicly available due to privacy or ethical restrictions. No separate statistical analysis plan was prepared.

## Notes

### Competing Interest Statement

The authors have declared no competing interest.

### Clinical Trial

UMIN000033948

### Author Declarations

This study was a single-center, two-arm, parallel-group RCT. The study was approved by the Ethics Committee of the National Center for Geriatric and Gerontology (no. 1104-3).

