## Supplementary Tables 1-6 for "Positive Photo Appreciation for Dementia program to improve mood and well-being in people living with early-stage Alzheimer’s disease or mild cognitive impairment and their caregivers: an exploratory randomized controlled trial"

**Supplementary Table 1. Description of outcome measures**

| Measures | Description and scoring |
| --- | --- |
| ***Participants living with cognitive impairment*** |  |
| **Psychological outcomes** |  |
| Center for Epidemiologic Studies Depression Scale (CES-D) | Depressive symptoms during the preceding week were assessed using 20 items. Each item is scored from 0 to 3, and total scores range from 0 to 60. Higher scores indicate more severe depressive symptoms. |
| Geriatric Depression Scale-15 items (GDS-15) | Assesses depressive symptoms in older adults using 15 yes/no questions referring to the preceding week. Responses indicating depressive symptoms receive one point. Total scores range from 0 to 15, with higher scores indicating more depressive symptoms. |
| Apathy Scale | Assesses reduced motivation, interest, and initiative using 14 items. Responses are scored from 0 to 3 and oriented toward greater apathy. Total scores range from 0 to 42, with higher scores indicating greater apathy. |
| Dementia Quality of Life instrument (D-QOL) | Assesses subjective quality of life comprising 29 items in five domains: self-esteem (4 items), positive affect (6 items), negative affect (11 items), belonging (3 items), and aesthetics (5 items). Each item is rated on a 5-point scale. Domain scores are item means (range from 1 to 5). Negative affect items were reverse-scored, with higher scores in every domain indicating better quality of life. |
| PERMA-Profiler | Assesses multidimensional well-being using 23 items rated from 0 to 10. Core domains include positive emotion, engagement, relationships, meaning, and accomplishment (each comprises three items); filler domains include overall well-being (16 items), happiness (1 item), physical health (3 items), negative emotion (3 items), and loneliness (1 item). Domain scores are item means; overall well-being is the mean of the 15 core items and the happiness item. All scores range from 0 to 10. Higher scores indicate more favorable outcomes except for negative emotion and loneliness, for which higher scores indicate worse outcomes. |
| Three-item UCLA Loneliness Scale (UCLA-LS-3) | Assesses perceived lack of companionship, exclusion, and isolation using three items ranging from 1 to 3. Item scores are summed from 3 to 9, with higher scores indicating greater loneliness. |
| Self-acceptance | A subscale of the Psychological Well-Being Scale, based on Ryff’s framework, assesses acceptance of oneself and one’s past. This includes 7 items rated on a six-point scale (score ranges from 7 to 42), with higher scores indicating greater self-acceptance. |
| **Cognitive outcomes** |  |
| Montreal Cognitive Assessment Japanese version (MoCA-J) | Assesses global cognitive function through tasks covering visuospatial/executive abilities, naming, attention, language, abstraction, delayed recall, and orientation. Total scores range from 0 to 30, with higher scores indicating better cognitive performance. |
| Digit Span Memory Test (DSMT) | Assesses auditory attention, short-term memory, and working memory through forward and backward recall of digit sequences. Each range from 0 to 16. In the present study, the two scores were summed up to obtain a total raw score ranging from 0 to 32, with higher scores indicating better performance. |
| Word Fluency Test (WFT) | Assesses verbal retrieval and executive control through three letter fluency tasks and three category fluency tasks, with 1 min allowed per task. Scores reflect the number of valid words generated, with higher scores indicating better performance. |
| Raven’s Coloured Progressive Matrices (RCPM) | Assesses nonverbal reasoning using 36 visual pattern-completion items in sets A, Ab, and B (12 items each). Participants select the missing element from 6 alternatives. Each correct response earns 1 point. Total scores range from 0 to 36 and set scores from 0 to 12, with higher scores indicating better performance. |
| Trail Making Test Parts A and B (TMT-A and TMT-B) | TMT-A requires connecting numbers in ascending order and assesses visual search, attention, and processing speed. TMT-B requires alternating between numbers and Japanese hiragana characters in sequence and additionally assesses set shifting. Completion time for each part was analyzed separately; shorter times indicate better performance. |
| **Functional outcomes** |  |
| Barthel Index (BI) | Assesses independence in 10 basic activities, including self-care, continence, transfers, and mobility. Scores are summed to give a total of 0 to 100, with higher scores indicating greater independence. |
| Lawton Instrumental Activities of Daily Living scale (Lawton IADL scale) | Assesses more complex everyday activities, including shopping, transportation, medication management, and handling finances. Total scores range from 0 to 5 for men and from 0 to 8 for women. In the present study, scores were standardized (mean = 0 and SD = 1) using the gender-specific baseline distributions. Higher scores indicate greater independence. |
| ***Caregivers*** |  |
| **Psychological outcomes** |  |
| Center for Epidemiologic Studies Depression Scale (CES-D) | Depressive symptoms during the preceding week were assessed using 20 items. Each item is scored from 0 to 3, and total scores range from 0 to 60. Higher scores indicate more severe depressive symptoms. |
| PERMA-Profiler | Assesses multidimensional well-being using 23 items rated from 0 to 10. Core domains include positive emotion, engagement, relationships, meaning, and accomplishment (each comprises three items); filler domains include overall well-being (16 items), happiness (1 item), physical health (3 items), negative emotion (3 items), and loneliness (1 item). Domain scores are item means; overall well-being is the mean of the 15 core items and the happiness item. All scores range from 0 to 10. Higher scores indicate more favorable outcomes except for negative emotion and loneliness, for which higher scores indicate worse outcomes. |
| Three-item UCLA Loneliness Scale (UCLA-LS-3) | Assesses perceived lack of companionship, exclusion, and isolation using three items ranging from 1 to 3. Item scores are summed from 3 to 9, with higher scores indicating greater loneliness. |
| Self-Compassion Scale Short Form (SCS-SF) | The 12-item scale assesses responses to personal difficulty using ratings from 1 to 5. Positive components comprise self-kindness, common humanity, and mindfulness; negative components comprise self-judgment, isolation, and over-identification. In the present study, overall scores (range from 12 to 60) and six subscale scores (from 2 to 10) were calculated. Negative-component items were reverse-scored. Higher scores indicate more compassionate or fewer uncompassionate responses. |
| Positive relations with others | A subscale of the Psychological Well-Being Scale, based on Ryff’s framework, assesses warm, trusting relationships with others. This includes 6 items rated on a six-point scale (score ranges from 6 to 36), with higher scores indicating more positive relationships. |
| Self-acceptance | A subscale of the Psychological Well-Being Scale, based on Ryff’s framework, assesses acceptance of oneself and one’s past. This includes 7 items rated on a six-point scale (score ranges from 7 to 42), with higher scores indicating greater self-acceptance. |
| **Caregiving-related outcomes** |  |
| Zarit Burden Interview (ZBI) | Assesses the perceived impact of caregiving on emotional, social, and personal life, using 22 items. Items are rated from 0 to 4 and summed from 0 to 88, with higher scores indicating greater caregiving burden. |
| Neuropsychiatric Inventory Questionnaire (NPI-Q) | Assesses the presence of 12 neuropsychiatric symptom domains in the participant during the preceding month. For each present symptom, caregivers rate severity from 1 to 3 and their associated distress from 0 to 5; absent symptoms contribute zero. Severity and distress are summed separately (range from 0 to 36 and from 0 to 60, respectively). Higher scores indicate greater symptom severity and caregiver distress, respectively. |

SD, standard deviation.

**Supplementary Table 2. Baseline characteristics and outcome scores of participants and caregivers**

|  |  | Control | Intervention |
| --- | --- | --- | --- |
|  |  | (n = 9) | (n = 8) |
|  |  | Mean (SD) | Mean (SD) |
| ***Participants living with cognitive impairment*** | |  |  |
| **Sociodemographic factors** |  |  |  |
| Age (years) |  | 77.1 (3.8) | 78.4 (4.3) |
| Gender, n (%) | Men | 5 ( 56) | 3 (38) |
|  | Women | 4 ( 44) | 5 (63) |
| Educational attainment, n (%) | Junior high school | 3 ( 33) | 3 (38) |
|  | High school | 4 ( 44) | 3 (38) |
|  | Technical school or junior college | 1 ( 11) | 2 (25) |
|  | University | 1 ( 11) | 0 ( 0) |
| Living arrangement, n (%) | Living alone | 0 ( 0) | 1 (13) |
|  | Living with others | 9 (100) | 7 (88) |
| **Psychological measurements** |  |  |  |
| CES-D |  | 8.9 (7.4) | 12.9 (14.9) |
| GDS-15 |  | 2.8 (2.3) | 4.9 (4.8) |
| Apathy Scale |  | 14.8 (4.6) | 15.6 (5.0) |
| D-QOL self-esteem |  | 3.2 (0.9) | 2.6 (1.3) |
| D-QOL positive affect |  | 3.4 (0.7) | 2.9 (1.3) |
| D-QOL negative affect |  | 1.6 (0.4) | 1.8 (0.6) |
| D-QOL belonging |  | 2.9 (0.7) | 3.0 (1.0) |
| D-QOL aesthetics |  | 3.1 (0.7) | 2.7 (1.2) |
| PERMA positive emotion |  | 5.9 (1.6) | 5.5 (2.7) |
| PERMA engagement |  | 6.5 (1.4) | 5.0 (2.3) |
| PERMA relationships |  | 5.9 (1.6) | 5.8 (1.5) |
| PERMA meaning |  | 5.8 (1.7) | 5.6 (2.6) |
| PERMA accomplishment |  | 5.9 (1.6) | 5.6 (2.7) |
| PERMA overall well-being |  | 6.4 (1.3) | 6.0 (2.2) |
| PERMA happiness |  | 6.7 (1.8) | 7.1 (2.4) |
| PERMA physical health |  | 6.6 (1.7) | 5.8 (2.1) |
| PERMA negative emotion |  | 2.3 (1.2) | 3.3 (2.6) |
| PERMA loneliness |  | 2.2 (2.3) | 2.3 (2.1) |
| UCLA-LS-3 |  | 3.6 (0.7) | 4.9 (2.6) |
| Self-acceptance |  | 29.6 (3.0) | 28.3 (3.5) |
| **Cognitive measurements** |  |  |  |
| MoCA-J |  | 19.2 (2.9) | 17.8 (3.9) |
| DSMT |  | 13.6 (3.8) | 14.5 (2.5) |
| WFT |  | 45.2 (11.4) | 52.5 (10.2) |
| RCPM total |  | 22.4 (7.3) | 29.1 (5.8) |
| RCPM part A |  | 8.8 (3.2) | 10.5 (1.8) |
| RCPM part Ab |  | 8.3 (3.8) | 10.3 (2.0) |
| RCPM part B |  | 5.3 (1.9) | 8.4 (2.8) |
| TMT-A (sec) |  | 188.3 (78.4) | 165.9 (71.9) |
| TMT-B (sec) |  | 278.6 (41.7) | 244.5 (68.6) |
| **Functional measurements** |  |  |  |
| Barthel Index |  | 97.2 (5.7) | 98.1 (5.3) |
| Lawton IADL Scale* |  | -0.1 (1.1) | 0.1 (0.8) |
| ***Caregivers*** |  |  |  |
| **Sociodemographic factors** |  |  |  |
| Age (years) |  | 67.9 (12.3) | 67 (13) |
| Gender, n (%) | Men | 2 ( 22) | 1 (13) |
|  | Women | 7 ( 78) | 7 (88) |
| Educational attainment, n (%) | Junior high school | 0 ( 0) | 2 (25) |
|  | High school | 7 ( 78) | 0 ( 0) |
|  | Technical school or junior college | 0 ( 0) | 3 (38) |
|  | University | 2 ( 22) | 2 (25) |
|  | Graduate school | 0 ( 0) | 1 (13) |
| Living arrangement, n (%) | Living with others | 9 (100) | 8 (100) |
| Relationship with the care recipient, n (%) | Spouse | 7 ( 78) | 4 (50) |
|  | Child | 2 ( 22) | 4 (50) |
| Caregiving duration (years) |  | 0.9 (1.2) | 1.3 (2.4) |
| **Psychological measurements** |  |  |  |
| CES-D |  | 9.2 (7.4) | 11.1 (6.3) |
| PERMA positive emotion |  | 7.3 (1.4) | 6.8 (1.7) |
| PERMA engagement |  | 7.9 (1.3) | 8.3 (1.1) |
| PERMA relationships |  | 6.9 (1.9) | 7.1 (1.8) |
| PERMA meaning |  | 6.7 (1.4) | 6.1 (2.1) |
| PERMA accomplishment |  | 6.6 (1.3) | 6.5 (1.7) |
| PERMA overall well-being |  | 7.6 (1.2) | 7.5 (1.6) |
| PERMA happiness |  | 8.1 (1.7) | 8.1 (1.7) |
| PERMA physical health |  | 6.2 (2.7) | 5.9 (2) |
| PERMA negative emotion |  | 4.6 (2.5) | 4.8 (2.2) |
| PERMA loneliness |  | 2.8 (2.2) | 4.0 (2.8) |
| UCLA-LS-3 |  | 4.4 (1.3) | 4.0 (1.2) |
| Positive relationships with others |  | 25.8 (4.9) | 27.5 (5.8) |
| Self-acceptance |  | 31.0 (2.5) | 30.5 (3.8) |
| SCS-SF overall |  | 37.8 (4.7) | 39.9 (4.6) |
| SCS-SF self-kindness |  | 5.9 (0.9) | 7.1 (2.2) |
| SCS-SF self-judgment |  | 6.6 (1.7) | 5.6 (2.4) |
| SCS-SF common humanity |  | 6.9 (0.9) | 7.4 (2.1) |
| SCS-SF isolation |  | 5.8 (1.5) | 5.3 (2.1) |
| SCS-SF mindfulness |  | 6.8 (1.2) | 8.0 (1.3) |
| SCS-SF over-identification |  | 5.9 (2.2) | 6.5 (2.6) |
| **Caregiving-related measurements** |  |  |  |
| ZBI |  | 17.7 (10.1) | 17.5 (11.3) |
| NPI-Q severity domain |  | 6.9 (9.8) | 5.9 (6.3) |
| NPI-Q distress domain |  | 3.4 (4.3) | 4.5 (3.5) |

CES-D, Center for Epidemiologic Studies Depression Scale; D-QOL, Dementia Quality of Life Instrument; DSMT, Digit Span Memory Test; GDS-15, Geriatrics Depression Scale-15 items; IADL, instrumental activities of daily living; MoCA-J, Japanese version of the Montreal Cognitive Assessment; NPI-Q, Neuropsychiatric Inventory-Questionnaire; RCPM, Raven’s Colored Progressive Matrices; SD, standard deviation; SCS-SF, Self-Compassion Scale-Short Form; TMT, Trail Making Test; UCLA-LS-3, UCLA Loneliness Scale-3 items; WFT, Word Fluency Test; ZBI, Zarit Burden Interview.

*Scores were standardized for each gender (mean = 0; SD = 1).

**Supplementary Table 3. The number of attendances in each intervention session in the intervention group**

| Pair ID | Complete status of the intervention periods | Participants living with cognitive impairment | | | | | | | | | | | | |  | Caregivers | | | | | | | | | | | | |
| --- | --- | --- | --- | --- | --- | --- | --- | --- | --- | --- | --- | --- | --- | --- | --- | --- | --- | --- | --- | --- | --- | --- | --- | --- | --- | --- | --- | --- |
|  |  | Attendance  number (%) | Attendance in each session | | | | | | | | | | | |  | Attendance  number (%) | Attendance in each session | | | | | | | | | | | |
|  |  |  | 1st | 2nd | 3rd | 4th | 5th | 6th | 7th | 8th | 9th | 10th | 11th | 12th |  |  | 1st | 2nd | 3rd | 4th | 5th | 6th | 7th | 8th | 9th | 10th | 11th | 12th |
| A | Complete | 12 (100%) | x | x | x | x | x | x | x | x | x | x | x | x |  | 12 (100%) | x | x | x | x | x | x | x | x | x | x | x | x |
| B | Complete | 11 (92%) | x | x | x | x | x | x |  | x | x | x | x | x |  | 11 (92%) | x | x | x | x | x | x |  | x | x | x | x | x |
| C | Dropout | 1 (8%) | x |  |  |  |  |  |  |  |  |  |  |  |  | 1 (8%) | x |  |  |  |  |  |  |  |  |  |  |  |
| D | Complete | 9 (75%) | x | x | x | x |  | x | x | x |  | x |  | x |  | 8 (67%) | x | x |  | x |  | x | x | x |  | x |  | x |
| E | Dropout | 2 (17%) |  | x | x |  |  |  |  |  |  |  |  |  |  | 2 (17%) |  | x | x |  |  |  |  |  |  |  |  |  |
| F | Complete | 12 (100%) | x | x | x | x | x | x | x | x | x | x | x | x |  | 2 (17%) |  |  |  |  |  | x |  |  |  |  |  | x |
| G | Complete | 12 (100%) | x | x | x | x | x | x | x | x | x | x | x | x |  | 10 (83%) | x | x | x | x | x | x | x | x | x | x |  |  |
| H | Complete | 12 (100%) | x | x | x | x | x | x | x | x | x | x | x | x |  | 11 (92%) | x | x |  | x | x | x | x | x | x | x | x | x |

x, attendance.

Caregivers were included in the study for those who received a pre-intervention assessment, and other caregivers who attended were not counted.

**Supplementary Table 4. Mood scores before and after each intervention session**

|  |  | Score before each session* | | |  |  | Score after each session* | | |
| --- | --- | --- | --- | --- | --- | --- | --- | --- | --- |
|  | n | Mean (SD) | Median | Min–Max |  | n | Mean (SD) | Median | Min–Max |
| ***Participants living with cognitive impairment*** |  |  |  |  |  |  |  |  |  |
| 1st | 7 | 5.6 (1.7) | 5.0 | 3.7–8.3 |  | 7 | 8.8 (1.1) | 8.8 | 7.1–10.0 |
| 2nd | 7 | 4.1 (1.8) | 4.8 | 0.0–5.0 |  | 7 | 8.1 (1.7) | 7.9 | 5.6–10.0 |
| 3rd | 7 | 4.5 (1.6) | 4.9 | 0.9–5.6 |  | 7 | 8.9 (1.1) | 9.1 | 7.0–10.0 |
| 4th | 6 | 5.0 (2.9) | 4.9 | 0.0–7.9 |  | 6 | 9.0 (0.9) | 8.9 | 7.7–10.0 |
| 5th | 5 | 6.4 (2.2) | 5.0 | 4.7–9.5 |  | 5 | 8.2 (1.9) | 8.9 | 4.9–9.4 |
| 6th | 6 | 6.1 (2.7) | 5.7 | 2.0–9.1 |  | 6 | 9.0 (1.0) | 9.2 | 7.2–10.0 |
| 7th | 5 | 4.9 (3.0) | 4.8 | 0.2–7.5 |  | 5 | 9.4 (0.5) | 9.5 | 8.8–10.0 |
| 8th | 6 | 5.7 (2.4) | 6.1 | 1.7–8.2 |  | 5 | 8.9 (0.9) | 9.2 | 7.9–10.0 |
| 9th | 5 | 5.6 (2.7) | 6.4 | 1.3–8.4 |  | 5 | 9.3 (0.6) | 9.3 | 8.5–10.0 |
| 10th | 6 | 6.1 (1.4) | 6.6 | 3.9–7.4 |  | 6 | 9.1 (0.8) | 9.2 | 8.0–10.0 |
| 11th | 5 | 6.7 (2.3) | 7.4 | 2.8–8.9 |  | 5 | 9.1 (0.4) | 9.0 | 8.7–9.7 |
| 12th | 6 | 7.1 (2.0) | 7.6 | 4.4–9.5 |  | 6 | 9.4 (1.0) | 9.9 | 7.6–10.0 |
| ***Caregivers*** |  |  |  |  |  |  |  |  |  |
| 1st | 6 | 6.2 (1.6) | 5.9 | 4.7–8.7 |  | 6 | 8.4 (2.0) | 9.2 | 4.7–10.0 |
| 2nd | 6 | 4.9 (1.0) | 4.8 | 3.5–6.7 |  | 6 | 8.1 (1.7) | 8.1 | 5.7–10.0 |
| 3rd | 4 | 6.2 (2.4) | 5.2 | 4.7–9.8 |  | 4 | 8.8 (1.3) | 9.1 | 7.1–9.9 |
| 4th | 5 | 4.3 (2.6) | 4.5 | 1.1–8.1 |  | 5 | 7.8 (2.2) | 8.0 | 4.6–10.0 |
| 5th | 4 | 4.8 (1.6) | 4.6 | 3.1–7.0 |  | 4 | 7.4 (1.7) | 7.1 | 5.7–9.6 |
| 6th | 6 | 5.4 (2.8) | 6.1 | 0.3–8.4 |  | 6 | 7.8 (2.6) | 8.1 | 2.8–10.0 |
| 7th | 4 | 4.5 (0.4) | 4.5 | 4.0–4.9 |  | 4 | 6.9 (2.1) | 6.3 | 5.1–9.9 |
| 8th | 5 | 5.1 (1.8) | 5.0 | 2.3–7.0 |  | 5 | 7.4 (2.3) | 8.2 | 4.8–9.6 |
| 9th | 4 | 5.9 (2.1) | 4.9 | 4.8–9.1 |  | 4 | 7.3 (2.1) | 7.3 | 4.9–9.8 |
| 10th | 5 | 5.0 (1.8) | 4.7 | 3.4–8.0 |  | 5 | 7.4 (2.4) | 8.4 | 4.9–10.0 |
| 11th | 3 | 6.0 (2.8) | 5.0 | 3.9–9.2 |  | 3 | 7.6 (2.2) | 7.3 | 5.6–10.0 |
| 12th | 5 | 5.3 (2.2) | 4.9 | 2.7–8.9 |  | 5 | 7.6 (2.1) | 7.2 | 5.4–9.9 |

*Assessed using a 10-cm Visual Analog Scale based on the question, “How do you feel now?” (range from 0 = feeling very bad to 10 = feeling very well).

**Supplementary Table 5. Sensitivity analysis by ANCOVA for post-intervention outcomes of the participant living with cognitive impairment**

|  | Coef. (95% CI) | *P*-value | Hedges’ *g* |
| --- | --- | --- | --- |
| **Psychological measurements** |  |  |  |
| CES-D | 3.16 (-2.56, 8.88) | 0.253 | 0.272 |
| GDS-15 | -0.18 (-2.77, 2.41) | 0.881 | -0.052 |
| Apathy Scale | 0.86 (-2.88, 4.61) | 0.626 | 0.166 |
| D-QOL self-esteem | 0.39 (-0.31, 1.08) | 0.247 | 0.328 |
| D-QOL positive affect | 0.89 (0.23, 1.55) | 0.013 | 0.833 |
| D-QOL negative affect | 0.25 (-0.18, 0.68) | 0.228 | 0.448 |
| D-QOL belonging | 0.51 (-0.08, 1.09) | 0.084 | 0.585 |
| D-QOL aesthetics | 0.28 (-0.36, 0.92) | 0.360 | 0.268 |
| PERMA positive emotion | 0.68 (-0.88, 2.25) | 0.360 | 0.287 |
| PERMA engagement | 1.59 (-0.49, 3.67) | 0.122 | 0.757 |
| PERMA relationships | 0.24 (-1.40, 1.88) | 0.755 | 0.145 |
| PERMA meaning | 1.27 (0.21, 2.33) | 0.023 | 0.526 |
| PERMA accomplishment | 0.55 (-0.69, 1.78) | 0.352 | 0.223 |
| PERMA overall well-being | 1.06 (-0.05, 2.17) | 0.060 | 0.531 |
| PERMA happiness | 0.42 (-0.63, 1.46) | 0.401 | 0.187 |
| PERMA physical health | -0.27 (-2.25, 1.70) | 0.768 | -0.132 |
| PERMA negative emotion | 0.26 (-1.06, 1.57) | 0.677 | 0.118 |
| PERMA loneliness | 1.59 (-0.69, 3.86) | 0.154 | 0.680 |
| UCLA-LS-3 | -0.43 (-1.82, 0.97) | 0.520 | -0.218 |
| Self-acceptance | 2.34 (-0.45, 5.12) | 0.093 | 0.654 |
| **Cognitive measurements** |  |  |  |
| MoCA-J | 3.93 (1.13, 6.74) | 0.010 | 1.259 |
| DSMT | -1.65 (-4.10, 0.80) | 0.168 | -0.469 |
| WFT | 5.85 (-4.51, 16.21) | 0.242 | 0.516 |
| RCPM total | -4.29 (-10.78, 2.21) | 0.176 | -0.594 |
| RCPM part A | -0.19 (-2.89, 2.51) | 0.881 | -0.064 |
| RCPM part Ab | -0.58 (-3.71, 2.55) | 0.694 | -0.166 |
| RCPM part B | -1.21 (-6.30, 3.89) | 0.615 | -0.582 |
| TMT-A (sec) | -0.14 (-73.10, 72.82) | 0.997 | -0.002 |
| TMT-B (sec) | 8.82 (-44.39, 62.03) | 0.722 | 0.154 |
| **Functional measurements** |  |  |  |
| Barthel Index | 2.77 (-2.13, 7.68) | 0.242 | 0.588 |
| Lawton IADL Scale* | -0.55 (-1.21, 0.11) | 0.093 | -0.525 |

ANCOVA, analysis of covariance; CES-D, Center for Epidemiologic Studies Depression Scale; coef., unstandardized regression coefficient; CI, confidence interval; D-QOL, Dementia Quality of Life Instrument; DSMT, Digit Span Memory Test; GDS-15, Geriatrics Depression Scale-15 items; IADL, instrumental activities of daily living; MoCA-J, Japanese version of the Montreal Cognitive Assessment; RCPM, Raven’s Colored Progressive Matrices; SD, standard deviation; TMT, Trail Making Test; UCLA-LS-3, UCLA Loneliness Scale-3 items; WFT, Word Fluency Test.

*Scores were standardized for each gender (mean = 0; SD = 1).

Values are estimated by ANCOVA using observations from individuals completing pre and post assessments (control = 9; intervention = 6). The analytical model included the corresponding outcome variable at baseline.

**Supplementary Table 6. Sensitivity analysis by ANCOVA for post-intervention outcomes of the caregivers**

|  | Coef. (95% CI) | *P*-value | Hedges’ *g* |
| --- | --- | --- | --- |
| **Psychological measurements** |  |  |  |
| CES-D | -1.50 (-7.02, 4.03) | 0.565 | -0.206 |
| PERMA positive emotion | 0.19 (-0.87, 1.26) | 0.700 | 0.117 |
| PERMA engagement | -0.47 (-1.71, 0.76) | 0.420 | -0.369 |
| PERMA relationships | -0.11 (-1.50, 1.28) | 0.864 | -0.057 |
| PERMA meaning | -0.31 (-2.11, 1.48) | 0.709 | -0.171 |
| PERMA accomplishment | -0.03 (-1.45, 1.39) | 0.965 | -0.019 |
| PERMA overall well-being | -0.01 (-0.99, 0.98) | 0.990 | -0.004 |
| PERMA happiness | 0.02 (-1.53, 1.56) | 0.983 | 0.009 |
| PERMA physical health | -0.80 (-2.63, 1.03) | 0.361 | -0.313 |
| PERMA negative emotion | 0.93 (-0.67, 2.53) | 0.230 | 0.371 |
| PERMA loneliness | 0.16 (-2.18, 2.50) | 0.885 | 0.060 |
| UCLA-LS-3 | 0.26 (-0.70, 1.22) | 0.569 | 0.192 |
| Positive relationships with others | -1.23 (-6.44, 3.98) | 0.617 | -0.220 |
| Self-acceptance | 2.28 (-1.17, 5.74) | 0.176 | 0.680 |
| SCS-SF overall | -1.24 (-5.94, 3.46) | 0.575 | -0.251 |
| SCS-SF self-kindness | -0.92 (-2.12, 0.29) | 0.125 | -0.521 |
| SCS-SF self-judgment | 0.81 (-1.09, 2.70) | 0.373 | 0.376 |
| SCS-SF common humanity | -0.76 (-2.50, 0.98) | 0.362 | -0.459 |
| SCS-SF isolation | 0.18 (-1.26, 1.62) | 0.788 | 0.095 |
| SCS-SF mindfulness | -0.34 (-1.67, 0.99) | 0.586 | -0.259 |
| SCS-SF over-identification | -0.21 (-1.77, 1.35) | 0.777 | -0.083 |
| **Caregiving-related measurements** |  |  |  |
| ZBI | 4.39 (-3.24, 12.02) | 0.234 | 0.389 |
| NPI-Q severity domain | 5.46 (-1.51, 12.43) | 0.114 | 0.619 |
| NPI-Q distress domain | 3.85 (0.06, 7.64) | 0.047 | 0.929 |

ANCOVA, analysis of covariance; CES-D, Center for Epidemiologic Studies Depression Scale; coef., unstandardized regression coefficient; CI, confidence interval; NPI-Q, Neuropsychiatric Inventory-Questionnaire; SD, standard deviation; SCS-SF, Self-Compassion Scale-Short Form; UCLA-LS-3, UCLA Loneliness Scale-3 items; ZBI, Zarit Burden Interview.

Values are estimated by ANCOVA using observations from individuals completing pre and post assessments (control = 9; intervention = 6). The analytical model included the corresponding outcome variable at baseline.
